# Prior infarcts in the left or right hemisphere and recovery from aphasia after a new left-hemisphere stroke

**DOI:** 10.64898/2026.12.24.26371445

**Authors:** Manuel Jose Marte, Julie C. Gudenkauf, Lindsey Kelly, Isidora Diaz-Carr, Andreia V. Faria, Melissa D. Stockbridge, Argye E. Hillis

## Abstract

Patients with a prior infarct are often excluded from aphasia research, and it is unclear whether and to what extent earlier damage to the left or right hemisphere worsens aphasia after a new left-hemisphere stroke and/or limits recovery. We studied 263 patients with acute left-hemisphere ischemic stroke, tested with the Western Aphasia Battery-Revised a median of 3 days after onset: 207 without a prior infarct, 33 with a prior left-hemisphere and 32 with a prior right-hemisphere infarct (9 had both). A model trained in first-stroke patients predicted each patient’s acute Aphasia Quotient (AQ) from the new lesion, and recovery was modeled in 127 followed patients. Neither adjusted acute AQ (both *p* ≥ .17) nor AQ relative to lesion-based prediction (both *p* ≥ .12) differed significantly with a prior left or right infarct. After larger new strokes, patients with a prior right infarct scored further below prediction than first-stroke patients (−18.5 points, *p* = .025; interaction with stroke size *p* = .021), unlike those with a prior left infarct (interaction *p* = .64). At the same acute AQ, first-stroke patients gained 22.5 points over 12 months, and both prior-infarct groups gained significantly less (prior left -12.1 points, 95% CI [-22.0, -2.3]; prior right -13.5, 95% CI [-22.8, -4.2]). A prior infarct was associated with less recovery over the first year, and first-stroke models may overestimate these patients’ outcomes.

## 1 Introduction

Ischemic strokes commonly occur in the context of earlier cerebrovascular injury. Silent infarcts are found in about 20% of healthy older adults and more than double the risk of a later stroke (Vermeer et al., 2007), 37% of patients with a first-ever clinical stroke have a chronic covert infarct on MRI (Vynckier et al., 2022), and in United States national surveillance, 30.2% of patients with acute ischemic stroke had a prior stroke or transient ischemic attack (Ziaeian et al., 2022). Brain atrophy is associated with greater neurological impairment after a new stroke (Fladt et al., 2025; Neal et al., 2026; Umarova et al., 2025), chronic infarcts, atrophy, and small vessel disease are associated with worse functional outcome (Goulart et al., 2026), white matter disease has been associated with more severe chronic aphasia (Busby et al., 2025), and composite “brain frailty” scores have been associated with poorer language outcome after acute aphasia (Wischmann et al., 2026). Brain frailty accounts attribute these associations to a reduced capacity to compensate for new injury (Fladt et al., 2025; Goulart et al., 2026; Umarova et al., 2025). Aphasia research has nonetheless often excluded such patients. Rehabilitation trials have excluded patients with pre-existing aphasia (Godecke et al., 2021; Nouwens et al., 2017), a prior stroke that caused aphasia (Van Der Meulen et al., 2016), or any prior stroke (Fridriksson, Rorden, et al., 2018; Zumbansen et al., 2022). In acute lesion-symptom mapping studies, previous infarcts are the single most frequent reason for exclusion (e.g., Kümmerer et al., 2013), and stroke history is reported for only 25.8% of aphasia datasets (RELEASE Collaboration, 2020). A recent review by an international group of aphasia researchers concluded that including patients with a previous stroke will be essential for generalizability (Wilson et al., 2027).

Earlier studies of subsets of the present cohort, including one that selected only for left subcortical stroke, found that recurrent stroke was not associated with acute language severity once total lesion volume was considered, although old lesion volume predicted follow-up language scores in a small group with recurrent stroke (Goldberg et al., 2021; Sharif et al., 2022). Those analyses grouped prior lesions broadly and used global language composites, but did not examine whether patients with a prior infarct perform as their new lesion would predict, how they perform on connected speech measures, or how quickly they recover, and clinicians therefore lack guidance on whether an old infarct, and the hemisphere affected, changes prognosis after a new left-hemisphere stroke.

Whether language ability after a left-hemisphere stroke relies on spared tissue in the left hemisphere, the right hemisphere, or both is still debated (Billot & Kiran, 2024; Turkeltaub et al., 2026; Wilson et al., 2027). For the right hemisphere, most of the evidence comes from functional activation and from the size or integrity of its structures, which indicate that it is engaged during language or associated with outcome (Forkel et al., 2014; Wilson & Schneck, 2021; Xing et al., 2016) but do not establish that it is functionally necessary. Relative necessity may be examined via studies of lesion data. That is, if spared tissue in either hemisphere supports language once the left hemisphere is damaged, its earlier loss should leave patients with worse language than the new left-hemisphere lesion predicts, and with less recovery. Patients who had an infarct before a new left-hemisphere stroke allow this test, and by comparing a prior left with a prior right infarct, we may examine whether the effect depends on the hemisphere in which tissue was lost or reflects earlier brain injury in general.

Hierarchical models of aphasia recovery propose that spared left-hemisphere language cortex supports the most complete recovery (Heiss & Thiel, 2006), with right-hemisphere homotopic and domain-general regions recruited as left-hemisphere damage becomes more extensive (Billot & Kiran, 2024; Kiran et al., 2019). On this account, a prior left infarct would damage the cortex that best supports recovery, and a prior right infarct would damage the homotopic regions proposed to take over language function. This functional takeover has been debated since the 19th century (Finger et al., 2003; Turkeltaub et al., 2026); regions that were not involved in language before the stroke are classically thought to take over language functions (vicariation) through engagement of quiescent homologues or “neurocomputational invasion” of non-language regions, whereas more recent accounts propose that right-hemisphere regions weakly active during language in health are upregulated (Stefaniak et al., 2021; Turkeltaub et al., 2026). Right homotopic regions have been described as the best available alternative because their connectivity and processing capacity resemble those of the damaged left regions (Billot & Kiran, 2024), and individuals with a more bilaterally distributed instantiation of language may be more resilient to a left-hemisphere stroke (for a review, see Wilson et al., 2027). Furthermore, interhemispheric competition accounts propose instead that right-hemisphere activity hinders neuroplasticity in perilesional left-hemisphere regions, although the evidence in aphasia is conflicting (reviewed in Billot & Kiran, 2024).

Several lines of evidence are, however, consistent with right-hemisphere contributions to language. In a large lesion study, right-hemisphere stroke alone impaired auditory sentence comprehension, particularly after damage to the right inferior frontal sulcus and the dorsal superior longitudinal fasciculus (Gajardo-Vidal et al., 2018). After left-hemisphere stroke, a larger right arcuate fasciculus predicted milder aphasia at six months (Forkel et al., 2014), right-hemisphere white matter integrity predicted speech fluency (Pani et al., 2016), right temporoparietal gray matter volume correlated with chronic language ability (Xing et al., 2016), and faster right-hemisphere atrophy was associated with poorer naming recovery (Neal et al., 2026), although in a smaller longitudinal study preserved right arcuate integrity correlated with poorer naming recovery (Keser et al., 2020). Case reports in which recovered aphasia worsened after a later right-hemisphere stroke show that some patients may come to depend on the right hemisphere (Basso et al., 1989; Cambier et al., 1983; Turkeltaub et al., 2012) despite the seemingly paradoxical, positive effects of inhibiting specific right-hemisphere homologues within the same sequential stroke patient (Turkeltaub et al., 2012). Finally, functional imaging is more equivocal, as a meta-analysis found only modest evidence for right homotopic recruitment (Wilson & Schneck, 2021), and in a functional MRI study of chronic left-hemisphere stroke survivors, right-hemisphere activation was modest relative to left-hemisphere activation and unrelated to lesion size (Turkeltaub et al., 2026).

Moreover, a prior right infarct could affect language directly. In a systematic review of research on right-hemisphere stroke, discourse coherence and cohesion were impaired in 18 of 22 studies and content and informativeness in 29 of 41 experiments, whereas counts of words and utterances were impaired in only 14 of 41 studies. Of five studies reporting aphasia severity with the Western Aphasia Battery, only one found an impairment (Blake et al., 2026). Accordingly, apragmatism has been proposed as a potential diagnostic label for these deficits in contextually appropriate language (Minga et al., 2023). Picture descriptions scored with reference to healthy adults may therefore detect an effect of a prior right infarct that measures of aphasia severity do not identify, even when the new left-hemisphere stroke is small.

Aphasia improves most in the first three months after stroke and more slowly thereafter (Marte et al., 2025). A recent review identified the integrity of the language network, neuroplasticity in the remaining brain, and time as the main determinants of recovery (Wilson et al., 2027). The cohorts that defined these trajectories often excluded prior strokes in language regions or their right-hemisphere homologues (Stefaniak et al., 2022; Wilson et al., 2023), so it has not been well established whether a chronic infarct constrains the trajectory of recovery by, for example, compromising the substrate for neuroplastic reorganization.

To begin addressing such questions, we studied 263 patients admitted with an acute left-hemisphere ischemic stroke to answer three questions (Figure 1). First, do acute aphasia severity, performance relative to lesion-based prediction, and picture description differ with a prior left or prior right infarct? Second, are acute outcomes related to the volume, location, or structural disconnection of the prior infarct? Third, does recovery over the first year differ with a prior infarct? Because hierarchical models predict a right-hemisphere contribution that increases with the extent of left-hemisphere damage (Billot & Kiran, 2024; Kiran et al., 2019), we hypothesized that a prior right infarct would lower acute scores below prediction, particularly after larger new strokes, alter picture description, and slow recovery, while the effect of a prior left infarct largely would be associated with the damage it added to the left language network (Goldberg et al., 2021). Brain frailty accounts instead predict less recovery after a prior infarct regardless of the side damaged (Fladt et al., 2025; Goulart et al., 2026).

**Figure 1.**
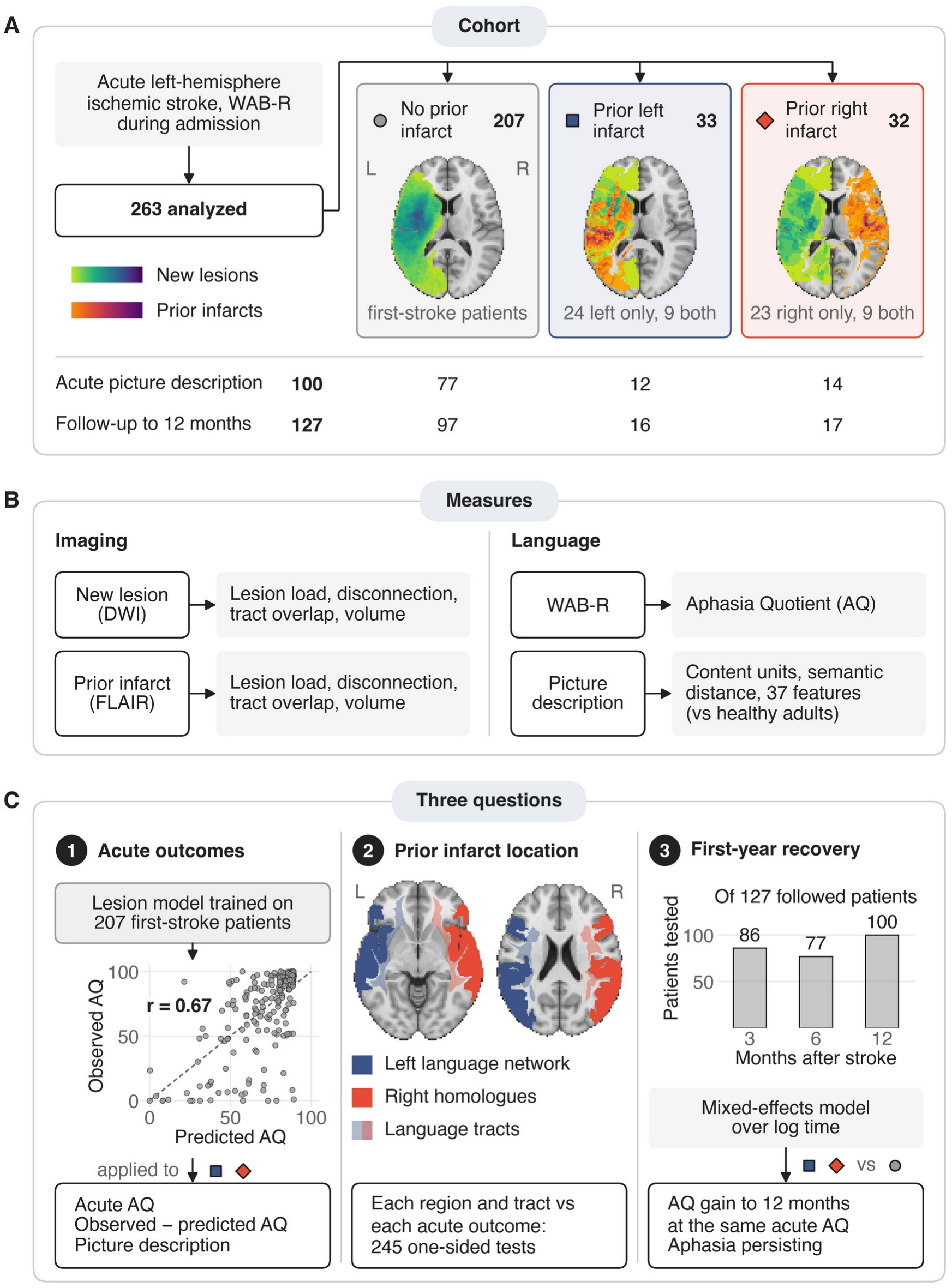
Study design. (A) Patients by prior infarct, with the numbers who gave an acute picture description and who were followed up. Brain images show new lesions (yellow-green to dark blue) and prior infarcts (orange to dark purple), darker where more patients have a lesion (Supplementary Figure S1). The 9 patients with prior infarcts in both hemispheres are counted in both prior-infarct groups. (B) Measures of the new lesion, the prior infarct, and language. (C) The study’s three questions, with observed against cross-validated predicted Aphasia Quotient (AQ) in first-stroke patients, the areas of interest, and the number of followed patients tested at each visit. DWI, diffusion-weighted imaging; FLAIR, fluid-attenuated inversion recovery; WAB-R, Western Aphasia Battery-Revised.

## 2 Methods

### 2.1 Ethics

The Johns Hopkins Medicine Institutional Review Board approved the study (NA_00042097), and participants or their legally authorized representatives provided written informed consent.

### 2.2 Participants

This retrospective analysis used prospectively collected clinical, language, and imaging data from patients admitted with acute ischemic stroke to Johns Hopkins Hospital or Johns Hopkins Bayview Medical Center. Patients with primary hemorrhage, stroke restricted to the brainstem or cerebellum, or other neurological conditions affecting language or cognition were not enrolled. A prior stroke was not an exclusion criterion. Eligible patients had an acute ischemic infarct in the left cerebral hemisphere on diffusion-weighted imaging and no acute right-hemisphere lesion, completed the Western Aphasia Battery-Revised (WAB-R) during the acute admission (median 3 days, interquartile range [IQR] 1-5), and had recorded age, sex, and new lesion volume. Of the 263 patients, 207 had no prior infarct, 24 had a prior infarct in the left hemisphere only, 23 in the right hemisphere only, and 9 in both (Figure 1A). That is, the prior left (n = 33) and prior right (n = 32) groups each include the 9 patients with prior infarcts in both hemispheres unless stated otherwise.

### 2.3 Neuroimaging

Acute left-hemisphere lesions were segmented on diffusion-weighted images with a validated deep learning pipeline (Liu et al., 2021), then manually reviewed by the first author while blinded to language scores, and normalized to MNI space. Prior strokes identified from the medical record were confirmed on admission fluid-attenuated inversion recovery (FLAIR) imaging. Following consensus imaging standards (Duering et al., 2023; Wardlaw et al., 2013), prior infarcts were defined as chronic ischemic lesions predating the acute lesion, with or without cavitation, outlined while blinded to language scores, and normalized with the transform derived for the acute images (Liu et al., 2021). A cerebral hemisphere was classified as having a prior infarct when its outlined chronic lesions, from one or more earlier strokes, totaled 0.5 mL or more (the volume of a lesion about 1 cm across, clearly larger than perivascular spaces, which are typically under 3 mm [Wardlaw et al., 2013; see Supplementary Methods]).

For each new lesion and prior infarct, we computed regional lesion load as the percentage of each of the 246 regions of the Brainnetome atlas damaged (Fan et al., 2016) and defined a 28-region left language network (inferior frontal, superior and middle temporal, inferior parietal, and insular subregions) with its right-hemisphere homologue. Structural disconnection of each region was estimated from the streamline atlas of the Lesion Quantification Toolkit (Griffis et al., 2021) as the proportion of the region’s tractography streamlines intersected by the lesion, and tract overlap as the percentage of each of 42 white matter tracts lesioned (Supplementary Methods).

### 2.4 Language assessments

Aphasia severity was measured with the WAB-R Aphasia Quotient (AQ; 0 to 100) at the first acute session. Aphasia was defined by AQ below 93.8 (Kertesz, 2007), and below 96.7 (Senthilkumar et al., 2026) in a sensitivity analysis. Supplementary Table S1 reports object naming, action naming, and other measures available in subsets of patients (Supplementary Methods).

Patients described the updated Cookie Theft (Berube et al., 2019) or Precarious Painter (Stockbridge et al., 2024) picture. Recordings were transcribed orthographically by trained staff, or transcribed automatically using CrisperWhisper v2 (Wagner et al., 2026) and checked against the audio. Content units were restricted to inventory items produced by at least one-third of healthy adults describing the same picture (Richardson & Dalton, 2016) (50 healthy adults for Cookie Theft (Berube et al., 2019) and 33 for Precarious Painter (Stockbridge et al., 2024)) and expressed as standard deviations (SD) from those healthy adults. When both pictures were described in one session (17 of 100), the two standardized scores were averaged.

For the 100 patients with an acute transcript, we extracted 37 features of speech output, fluency, lexical specificity, grammar, informativeness, and predictability with an extension of an automated spoken discourse pipeline (Lee et al., 2026; Marte et al., 2026) and standardized them against healthy adults describing the same picture (Supplementary Methods, Supplementary Table S2). Semantic distance from healthy descriptions was the cosine distance between the pretrained sentence embedding of each description and the mean embedding of healthy adults’ descriptions of the same picture. Features correlated with sample length in healthy adults, including semantic distance, were residualized on log word count in the healthy groups. To reduce the number of comparisons, features were also averaged into five domain composites defined for this study (Supplementary Table S2). Each composite is the mean of its standardized features, with the sign reversed for features on which higher values indicate poorer performance, so that higher values are closer to healthy adults. The WAB-R and picture description stimuli were administered again at 3, 6, and 12 months to patients who returned for follow-up.

### 2.5 Statistical analysis

#### Acute outcomes

Acute AQ was modeled by linear regression comparing patients with a prior left and a prior right infarct with patients without a prior infarct, adjusted for the log volume of each prior infarct (natural logarithm of 1 plus the volume in mL, as for new lesions), mean-centered within its group so that group terms describe an average-sized prior infarct, and for log new lesion volume, age, and education. Patients with prior infarcts in the left hemisphere only, the right hemisphere only, or both were also modeled as three separate groups. Object and action naming, nonverbal semantics, and spelling were analyzed with the same model. In patients who completed the Patient Health Questionnaire-9, depressive symptoms were compared between groups at the same AQ, and acute AQ was also adjusted for depressive symptoms (Supplementary Table S1). Presence of aphasia was analyzed by logistic regression, with aphasia coded as 1 and within normal limits per the WAB-R as 0. Discourse outcomes were modeled with the same group indicators, log new lesion volume, age, education, and picture stimulus, each feature and composite model also adjusted for acute AQ, to isolate discourse differences above and beyond global aphasia severity. Benjamini-Hochberg correction was applied across the 74 feature tests and separately across the 10 composite tests (*q*).

#### Lesion-based prediction

To test whether a prior infarct lowers acute performance below the level predicted from the new left-hemisphere lesion, we trained ridge regression, an established approach to predicting post-stroke language deficits (e.g., Salvalaggio et al., 2020), on regional lesion load, regional disconnection, tract overlap, and log new lesion volume in the 207 first-stroke patients. Regions and tracts were screened in the training data (at least 5% involvement in at least five patients), with criteria similar to those of earlier region-based analyses (Magnotti et al., 2023; Weaver et al., 2023) because excluding rarely lesioned areas improves validity in the areas tested (Sperber & Karnath, 2017). The penalty was tuned within each fold of 10-fold cross-validation repeated 10 times. The final model was fitted to all first-stroke patients and applied unchanged to patients with prior infarcts. First-stroke patients were instead predicted by the cross-validation models trained without them, so that no patient was predicted by a model fitted to their own data. Prediction error was compared with that of a model of log new lesion volume alone, to examine whether lesion location and disconnection improve prediction beyond lesion size. Observed minus predicted AQ (negative when language is worse than predicted) was tested against zero in each group (i.e., one-sample *t*-test) and compared between groups, including directly between the two prior-infarct groups, with adjustment for predicted AQ, age, and education. Patients with a prior infarct were thereby compared with first-stroke patients whose new lesions predicted the same AQ, and a lower score in this comparison would suggest that the prior infarct added to the acute deficit. This comparison was also made with the three separate groups.

In an analysis motivated by hierarchical models of aphasia recovery, we tested whether this gap depended on new stroke size by dividing patients at the median of new lesion volume (10.4 mL) and comparing each prior-infarct group with first-stroke patients in the same size category. This comparison was checked by adjustment for residual confounding by lesion volume, a permutation test, prediction from lesion volume alone, observed AQ as the outcome, and an interaction with continuous lesion volume. The interaction with stroke size was also tested for the semantic distance measure. We used nested cross-validation to test whether adding prior left and prior right infarcts as predictors reduced prediction error (Supplementary Methods, Supplementary Table S3).

#### Volume and location of the prior infarct

Prior infarct volume was related to acute AQ and, among patients with a prior infarct, to observed minus predicted AQ. Acute AQ, content units, and semantic distance were related to the percentage of each Brainnetome region lesioned or disconnected by the prior infarct and to its overlap with each tract. Tests were restricted to the areas of interest, namely the left language network, its right homologue, and seven language tracts in each hemisphere (the arcuate, inferior fronto-occipital, inferior longitudinal, middle longitudinal, and uncinate fasciculi, the third branch of the superior longitudinal fasciculus, and the frontal aslant tract; Figure 1C, Supplementary Methods). Only regions and tracts affected in at least five patients (Sperber & Karnath, 2017; Weaver et al., 2023) were tested, with adjustment for prior infarct volume on that side and the covariates above. Because damage was expected to worsen rather than improve performance, tests were one-sided (i.e., lower AQ and content units, greater semantic distance), with permutation *p* values from 100,000 permutations (Winkler et al., 2014) and Benjamini-Hochberg correction within each outcome and measure, and for regions within each hemisphere.

#### Recovery

We fitted linear mixed-effects models, with correlated patient-level random intercepts and slopes, to AQ at the acute, 3-, 6-, and 12-month visits of the 127 patients with at least one follow-up. Because gains in aphasia are largest early and become progressively smaller (Wilson et al., 2023; Wilson et al., 2027), time entered the models on a logarithmic scale, which fitted substantially better than linear time (Supplementary Methods). Models included interactions of time with prior infarct status, prior infarct volume, and acute AQ, so that groups were compared at the same starting severity, and adjusted for log new lesion volume, age, and education. Group differences are reported as the model-estimated difference in AQ gain from the acute test to 12 months, and the two prior-infarct groups were also compared directly. In separate sensitivity analyses, we modeled patients with prior infarcts in both hemispheres as their own group, adjusted for sex, included only patients with acute aphasia, and treated visit as a categorical variable. Object naming at last follow-up and content units and semantic distance over the year were also compared between groups as data availability permitted (Supplementary Table S1). Persistence of aphasia at last follow-up among patients with acute aphasia was compared by Fisher exact test.

#### Sample size and preregistration

The study was not preregistered. With these group sizes, we had 80% power to detect differences from first-stroke patients of 13 to 14 points in acute AQ, in observed minus predicted AQ, and in AQ gain to 12 months (Supplementary Methods).

#### Software and code

Estimates are reported with 95% confidence intervals (CI) and two-sided *p* values unless stated otherwise. Mixed-effects models were fitted in R 4.4.2 (lme4, lmerTest) and the remaining analyses in Python 3.12 (scikit-learn, scipy, statsmodels, numpy, pandas, nibabel). Analysis code will be made publicly available at https://github.com/mjmarte/prior-infarct-aphasia-recovery before publication.

### 2.6 Data and code availability

Our data are available from the Vivli controlled repository using the Sponsor Protocol ID: NA_00042097 (https://doi.org/10.25934/PR00012002). The identifiable data may not be shared publicly, as they represent clinical protected health information in participants who did not consent to have their data banked. Currently, data are available upon request to the authors, subject to review by the Johns Hopkins University School of Medicine Institutional Review Board (contact via) resulting in a formal data sharing agreement.

## 3 Results

### 3.1 Patients and prior infarcts

Prior infarcts were small (Table 1), with six prior infarcts of 10 mL or more in each hemisphere (up to 50.0 mL on the left and 58.2 mL on the right), and scattered across each hemisphere (Supplementary Figure S1). Prior left infarcts involved a median of 0.8% of the left language network and disconnected 5.9% of its streamlines. The corresponding medians were 1.2% and 5.6% for prior right infarcts in the right homologue, and 0.5% and 14.5% for new lesions in the left language network. On average, patients had similar admission severity on the National Institutes of Health Stroke Scale (NIHSS) irrespective of prior stroke (both *p* ≥ .24). As expected, patients with a prior infarct were older than first-stroke patients, and the difference was significant with a prior right infarct (*p* = .013) but not with a prior left infarct (*p* = .22). The prior-left group had smaller new lesions (*p* = .021), included fewer women (*p* = .005), and was tested slightly later (*p* = .009; Table 1).

**Table 1.** Characteristics of the patients by prior infarct.

| Characteristic | No prior infarct (n = 207) | Prior left infarct (n = 33) | Prior right infarct (n = 32) | *p*, prior left | *p*, prior right |
|---|---|---|---|---|---|
| Age, years | 62.0 (54.0–72.0) | 64.0 (54.0–76.0) | 66.5 (61.5–77.0) | .22 | .013 |
| Women, n (%) | 105 (51%) | 8 (24%) | 12 (38%) | .005 | .19 |
| Right-handed, n (%) | 186 (90%) | 31 (94%) | 29 (91%) |  |  |
| Education, years | 14.0 (12.0–16.0) | 12.0 (12.0–16.0) | 12.0 (12.0–16.0) | .17 | .15 |
| New left-hemisphere lesion volume, mL | 10.8 (2.0–42.9) | 3.9 (1.1–15.9) | 5.2 (1.1–29.9) | .021 | .27 |
| Prior infarct volume, mL |  | 2.3 (1.1–5.4) | 3.1 (1.6–9.1) |  |  |
| Admission NIHSS | 4.0 (1.0–7.2) | 5.0 (1.6–9.5) | 5.0 (1.9–8.4) | .24 | .41 |
| Days from onset to testing | 2.0 (1.0–4.8) | 4.0 (2.0–7.0) | 3.0 (1.8–4.2) | .009 | .55 |
| Acute WAB-R AQ | 85.8 (54.3–96.5) | 88.8 (62.4–91.9) | 79.7 (46.0–90.9) | .86 | .31 |
| Acute aphasia (AQ < 93.8), n (%) | 142 (69%) | 26 (79%) | 26 (81%) |  |  |
| Acute picture descriptions, n | 77 | 12 | 14 |  |  |
| Follow-up AQ at 3, 6, or 12 months, n | 97 | 16 | 17 |  |  |

Note: Median (interquartile range) unless stated. The 9 patients with prior infarcts in both hemispheres appear in both prior-infarct columns. *p* values are for comparisons with patients without a prior infarct (Mann-Whitney test; Fisher exact test for sex). Missing values were imputed for handedness (4 patients), education (6), admission NIHSS (29), and days from onset to testing (12; Supplementary Methods). NIHSS, National Institutes of Health Stroke Scale; WAB-R AQ, Western Aphasia Battery-Revised Aphasia Quotient.

### 3.2 Acute severity and lesion-based prediction (question 1)

Adjusted for prior infarct volume, new lesion volume, age, and education, neither acute AQ (prior left -4.5 points, 95% CI [-14.0, 5.0], *p* = .36; prior right -6.8 points, 95% CI [-16.5, 2.9], *p* = .17) nor the odds of aphasia (*p* = .088 and .25) differed significantly with a prior infarct (Table 2, Figure 2A). At the higher cutoff (AQ < 96.7), the odds of aphasia were higher with a prior left infarct (odds ratio 3.64, 95% CI [1.02, 12.95], *p* = .046) but not with a prior right infarct (1.60, 95% CI [0.35, 7.28], *p* = .54). Neither prior-infarct group differed significantly in object or action naming, nonverbal semantics, or spelling to dictation (all *p* ≥ .14; Supplementary Table S1). At the same AQ, depressive symptoms on the Patient Health Questionnaire-9 were more severe with a prior right infarct (5.2 points, 95% CI [2.8, 7.6], *p* < .001) but not with a prior left infarct (−0.1 points, 95% CI [-2.4, 2.3], *p* = .94). The questionnaire was completed by 146 patients, and the proportion who completed it did not differ significantly between either prior-infarct group and first-stroke patients (Fisher exact test, both *p* = .19). In these patients, acute AQ was significantly lower with a prior right infarct (*p* = .010), and adjustment for depressive symptoms did not attenuate this difference (*p* = .002). Acute AQ did not differ significantly with a prior left infarct before or after this adjustment (*p* = .61 and .62; Supplementary Table S1).

**Table 2.** Acute severity, lesion-based prediction, and first-year recovery by prior infarct.

| Outcome | Total n (prior left, prior right) | Prior left infarct, estimate [95% CI] | *p* | Prior right infarct, estimate [95% CI] | *p* |
|---|---|---|---|---|---|
| *Acute severity* |  |  |  |  |  |
| WAB-R AQ, points | 263 (33, 32) | -4.5 [-14.0, 5.0] | .36 | -6.8 [-16.5, 2.9] | .17 |
| Aphasia (AQ < 93.8), odds ratio | 263 (33, 32) | 2.53 [0.87, 7.35] | .088 | 1.98 [0.61, 6.36] | .25 |
| *Observed minus predicted AQ, points* |  |  |  |  |  |
| All patients | 263 (33, 32) | -2.8 [-11.8, 6.1] | .53 | -7.2 [-16.3, 1.8] | .12 |
| Smaller new stroke (< 10.4 mL) | 131 (19, 18) | -4.1 [-12.5, 4.4] | .35 | 0.9 [-7.7, 9.4] | .84 |
| Larger new stroke (≥ 10.4 mL) | 132 (14, 14) | -6.2 [-22.4, 10.1] | .45 | -18.5 [-34.7, -2.4] | .025 |
| *Recovery over the first year* |  |  |  |  |  |
| AQ gain from acute test to 12 months, points | 127 (16, 17) | -12.1 [-22.0, -2.3] | .017 | -13.5 [-22.8, -4.2] | .005 |
| Aphasia persisting at last follow-up, n of N (%)<sup>a</sup> | 87 (13, 14) | 10 of 13 (77%) | .13 | 12 of 14 (86%) | .034 |

Note: Estimates compare each prior-infarct group with patients without a prior infarct and are adjusted as described in the Methods. The total n includes the patients without a prior infarct. Negative differences in points indicate worse language, and odds ratios above 1 indicate higher odds of aphasia. <sup>a</sup>Among followed patients with acute aphasia (33 of 63, 52%, without a prior infarct; Fisher exact test). WAB-R AQ, Western Aphasia Battery-Revised Aphasia Quotient.

**Figure 2.**
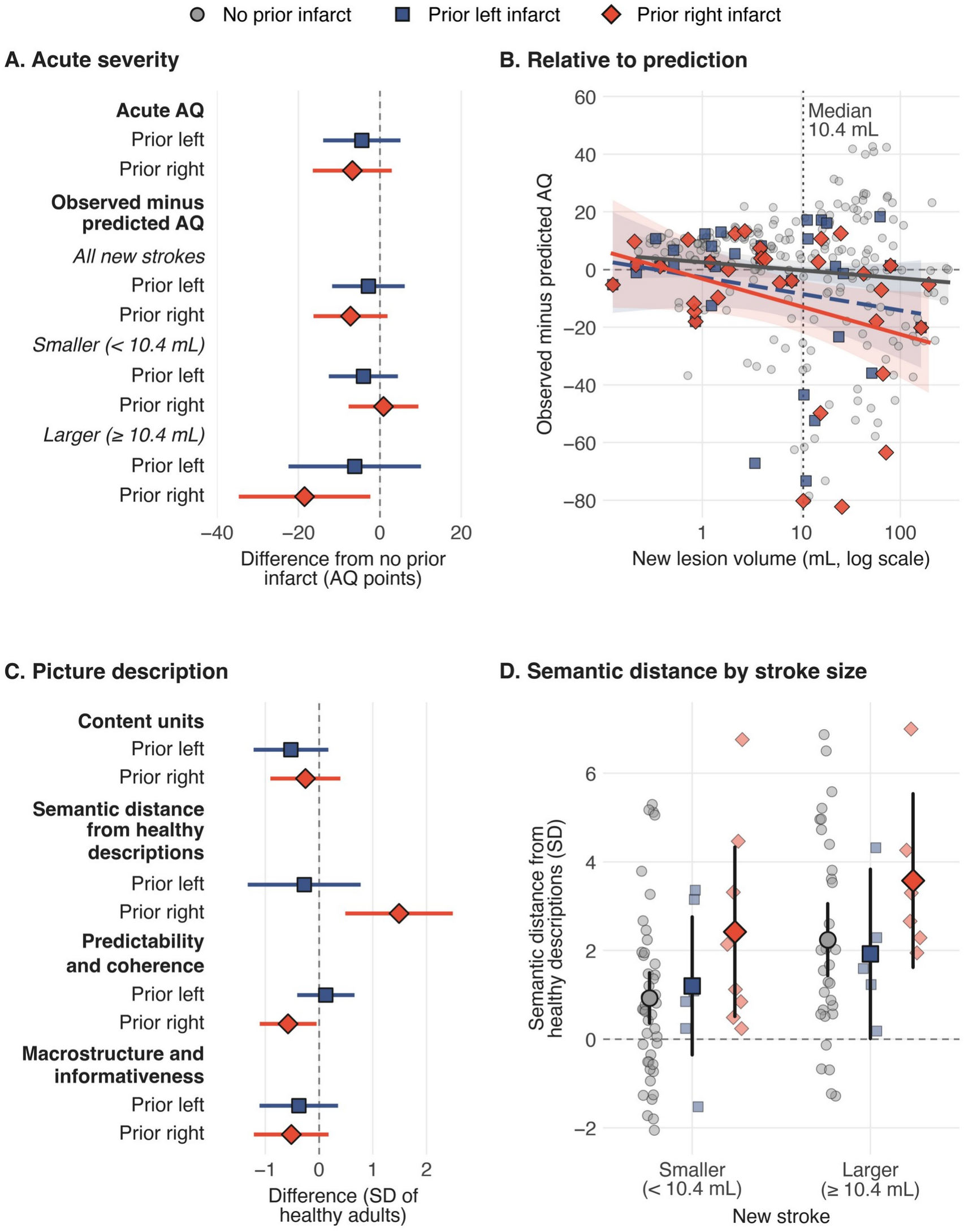
Acute severity, lesion-based prediction, and picture description. (A) Adjusted differences from patients without a prior infarct in acute AQ and in observed minus predicted AQ, overall and by new stroke size. (B) Observed minus predicted AQ by new lesion volume, with linear fits (prior left infarct dashed) and the cohort median (dotted line). (C) Adjusted differences in picture description measures. (D) Semantic distance from healthy descriptions by new stroke size (small symbols, patients; large symbols, unadjusted group means). Bars and bands are 95% CIs. Negative values indicate worse language, except that greater semantic distance indicates descriptions less like those of healthy adults. Patients with prior infarcts in both hemispheres appear in both prior-infarct groups (n = 263 in A and B; n = 100 in C and D).

The lesion-based model predicted acute AQ in first-stroke patients with a cross-validated *r* of 0.67 (95% CI [0.57, 0.76]) and a mean absolute error of 17.1 points, lower than the 18.6 points of a model using lesion volume alone. Applied to patients with prior infarcts, it overestimated acute AQ with a prior right infarct (mean observed minus predicted -10.5 points, 95% CI [-19.7, -1.4], *p* = .025) but not significantly with a prior left infarct (−6.1 points, 95% CI [-14.5, 2.4], *p* = .15). Compared with first-stroke patients whose new lesions predicted the same AQ, and with adjustment for age and education, patients with a prior left infarct (−2.8 points, 95% CI [-11.8, 6.1], *p* = .53) or a prior right infarct (−7.2 points, 95% CI [-16.3, 1.8], *p* = .12) did not score significantly lower (Table 2), and the two prior-infarct groups did not differ significantly from each other (*p* = .53). When the 9 patients with prior infarcts in both hemispheres were modeled as a separate group, patients whose prior infarct was confined to the right hemisphere scored 11.9 points further below prediction than first-stroke patients (95% CI [-22.2, -1.6], *p* = .024), whereas the difference for patients whose prior infarct was confined to the left hemisphere was not significant (−7.4 points, 95% CI [-17.5, 2.8], *p* = .15; Supplementary Table S1).

In the comparison of larger with smaller new strokes, the gap from prediction with a prior right infarct differed by stroke size (Figure 2A, B). With smaller new strokes (below 10.4 mL), observed minus predicted AQ did not differ significantly between patients with a prior right infarct and first-stroke patients (0.9 points, 95% CI [-7.7, 9.4], *p* = .84). With larger new strokes, observed minus predicted AQ was 18.5 points lower with a prior right infarct than in first-stroke patients (95% CI [-34.7, -2.4], *p* = .025; interaction *p* = .021). With a prior left infarct, the gap did not differ significantly by stroke size (interaction *p* = .64), and patients did not score significantly further below prediction than first-stroke patients after smaller or larger strokes (both *p* ≥ .35; Table 2).

Among larger strokes, new lesion volume was similar with a prior right infarct and without a prior infarct (median 49.9 and 42.5 mL) and lower with a prior left infarct (20.1 mL, Mann-Whitney *p* = .027). The gap from prediction with a prior right infarct after larger strokes remained significant with adjustment for lesion volume (−19.0 points, 95% CI [-35.3, -2.6], *p* = .024) and under a permutation test (*p* = .025), but not with prediction from lesion volume alone (*p* = .11) or with observed AQ as the outcome (*p* = .11; see Supplementary Table S3). With lesion volume modeled continuously, the interaction was not significant for a prior left (−0.5 points per log mL, 95% CI [-7.1, 6.2], *p* = .89) or a prior right infarct (−4.1, 95% CI [-10.1, 1.8], *p* = .17).

In nested cross-validation with all 263 patients, adding prior left and prior right infarcts as predictors removed the mean overestimate in both groups (mean observed minus predicted AQ changed from -4.3 to 0.1 points with a prior left infarct and from -8.6 to 0.0 points with a prior right infarct). Predictions for individual patients did not improve, however, as mean absolute error was 2.4 points higher with a prior left infarct (*p* = .012) and 2.3 points higher with a prior right infarct (*p* = .11; Supplementary Table S3).

### 3.3 Discourse (question 1)

Mean content units were 1.8 to 2.3 SD below healthy adults across the three groups and did not differ significantly with a prior left (−0.52 SD, 95% CI [-1.22, 0.17], *p* = .14) or prior right infarct (−0.26 SD, 95% CI [-0.91, 0.39], *p* = .44; Table 3, Figure 2C). With adjustment for acute AQ, content units were lower with a prior left infarct (−0.63 SD, 95% CI [-1.17, -0.09], *p* = .024) but not with a prior right infarct (0.12 SD, 95% CI [-0.40, 0.63], *p* = .65), and the difference with a prior left infarct was not present when sample length was also taken into account (*p* = .88; Supplementary Table S2). After adjustment for acute AQ, the semantic distance of descriptions from those of healthy adults was 1.49 SD greater with a prior right infarct than in first-stroke patients (95% CI [0.49, 2.49], *p* = .004), and the predictability and coherence composite was lower (−0.58 SD, 95% CI [-1.11, -0.05], *p* = .032). Neither difference remained significant after correction for multiple comparisons, however (*q* = .24 and .32). Unlike the gap from prediction, the difference in semantic distance did not vary significantly with the size of the new stroke (interaction 0.92 SD, 95% CI [-1.10, 2.94], *p* = .37; Figure 2D), and it was smaller and not significant without adjustment for sample length (0.64 SD, 95% CI [-0.19, 1.46], *p* = .13; Supplementary Table S2). Neither semantic distance nor any composite differed significantly with a prior left infarct (all *p* ≥ .31).

**Table 3.** Acute picture description measures by prior infarct.

| Measure: definition or components | Total n (prior left, prior right) | Prior left infarct, difference [95% CI] | *p* | Prior right infarct, difference [95% CI] | *p* |
|---|---|---|---|---|---|
| Content units: share of the picture’s main content items named by at least one-third of healthy adults | 100 (12, 14) | -0.52 [-1.22, 0.17] | .14 | -0.26 [-0.91, 0.39] | .44 |
| Semantic distance from healthy descriptions: cosine distance between the sentence embedding of the whole description and the mean embedding of healthy adults’ descriptions (higher is farther)<sup>a</sup> | 100 (12, 14) | -0.28 [-1.33, 0.77] | .60 | 1.49 [0.49, 2.49] | .004 |
| *Domain composites (higher is closer to healthy adults)<sup>a</sup>* |  |  |  |  |  |
| Macrostructure and informativeness: content units, content units per 100 words, utterances with no content units, semantic distance | 100 (12, 14) | -0.38 [-1.11, 0.35] | .31 | -0.52 [-1.21, 0.18] | .14 |
| Fluency and efficiency: words produced, filled pauses, repetitions, word cut-offs | 100 (12, 14) | 0.38 [-2.33, 3.09] | .78 | -0.88 [-3.46, 1.69] | .50 |
| Lexical specificity: lexical diversity, Honoré’s statistic, content-word frequency, noun age of acquisition, noun share, pronouns relative to nouns | 100 (12, 14) | -0.01 [-0.91, 0.88] | .97 | 0.32 [-0.53, 1.17] | .46 |
| Syntactic complexity: dependency distance, subordinating conjunctions, verbs per sentence, inflected verbs, short utterances, fragments | 88 (12, 13) | 0.12 [-0.39, 0.63] | .64 | -0.13 [-0.64, 0.37] | .60 |
| Predictability and coherence: word surprisal, local coherence, restatement of earlier content | 87 (12, 13) | 0.12 [-0.41, 0.66] | .64 | -0.58 [-1.11, -0.05] | .032 |

Note: Differences in SD of healthy adults describing the same picture, from patients without a prior infarct, adjusted for log new lesion volume, age, education, and picture stimulus. <sup>a</sup>Also adjusted for acute AQ. Of the 100 patients, 77 had no prior infarct, and 3 had prior infarcts in both hemispheres and are counted in both groups. The syntactic complexity composite and the predictability and coherence composite are measured across utterances and could not be computed for descriptions with fewer than two utterances or without marked utterance boundaries (12 and 13 patients, respectively). No feature or composite remained significant after correction for multiple comparisons (Supplementary Table S2).

### 3.4 Volume and location of the prior infarct (question 2)

Prior infarct volume on either side was not associated with acute AQ (left 1.9 points per log mL, 95% CI [-7.8, 11.5], *p* = .70; right -4.5, 95% CI [-14.0, 5.0], *p* = .35) or, among patients with a prior infarct, with observed minus predicted AQ (left *p* = .77, right *p* = .38). Within the areas of interest, no measure of the prior infarct was associated with lower acute AQ, fewer content units, or greater semantic distance after correction (245 tests, smallest *q* = .18; Supplementary Table S4). Before correction, four associations, all with acute AQ, had *p* < .05 (Figure 3): lesion load in the left caudal superior temporal gyrus (*p* = .012), left primary auditory cortex (*p* = .038), and right ventral anterior insula (*p* = .009), and disconnection of the left anterior superior temporal sulcus (*p* = .044).

**Figure 3.**
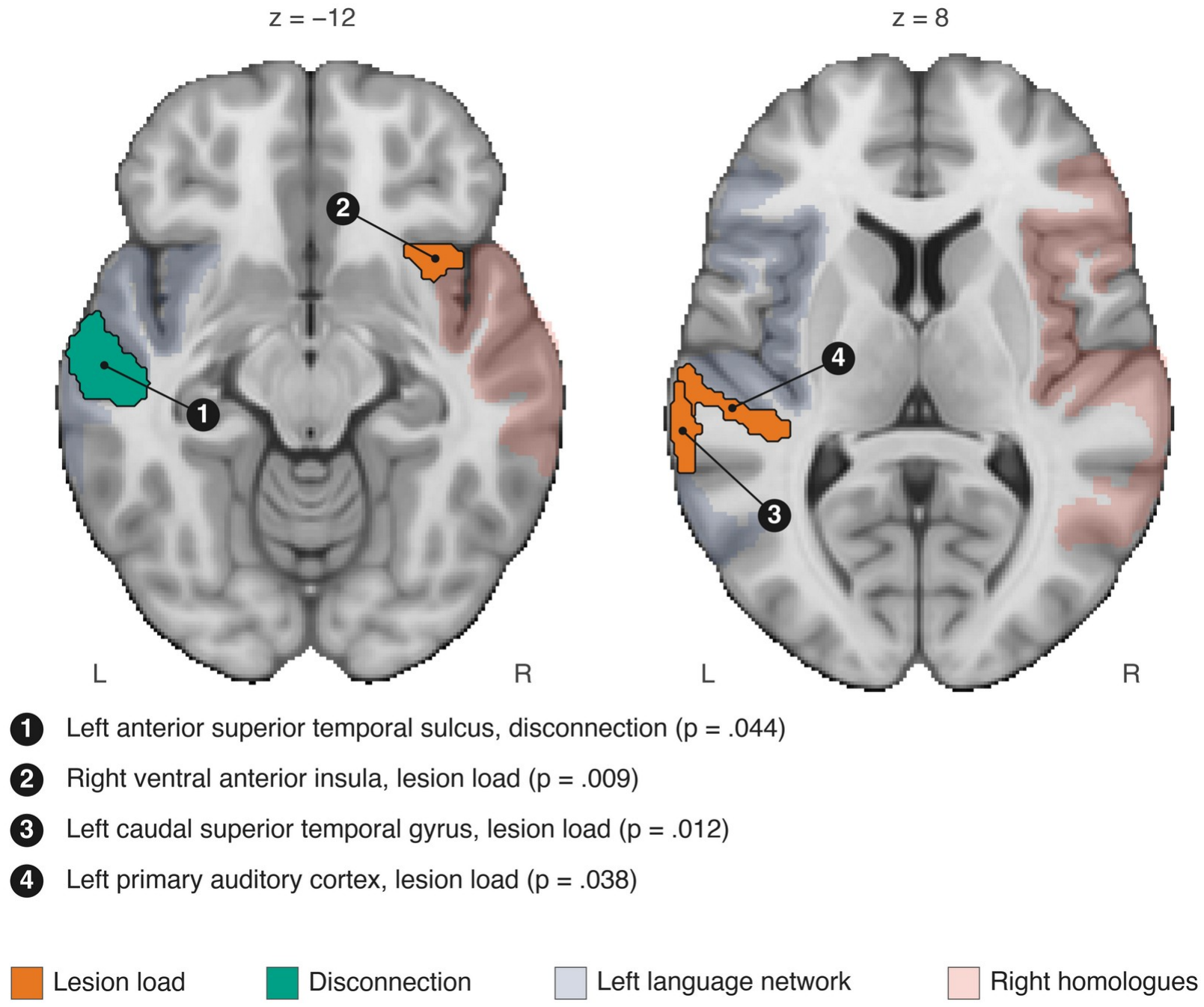
Atlas regions in which lesion load or disconnection by the prior infarct was associated with lower acute AQ before correction (*p* < .05, none significant after correction). No tract measure reached *p* < .05. Numbered regions are outlined on axial slices of the MNI template, with the left language network and its right homologue shaded. Lesion load is the percentage of the region within the prior infarct, and disconnection is the proportion of the region’s streamlines that it intersected (n = 263).

### 3.5 Recovery over the first year (question 3)

Among the 127 followed patients, mean acute AQ was 71.0 in first-stroke patients, 64.2 with a prior left infarct (Mann-Whitney *p* = .44), and 49.0 with a prior right infarct (*p* = .023; Figure 4A). At the same acute AQ, first-stroke patients gained 22.5 AQ points from the acute test to 12 months (95% CI [19.0, 25.9]), and both prior-infarct groups gained significantly less (prior left -12.1 points, 95% CI [-22.0, -2.3], *p* = .017; prior right -13.5 points, 95% CI [-22.8, -4.2], *p* = .005; Table 2, Figure 4B, C). The two prior-infarct groups did not differ significantly (−1.3 points, 95% CI [-15.7, 13.0], *p* = .85). Of note, these groups share the 3 followed patients who had prior infarcts in both hemispheres. With those patients modeled as a separate group, the difference from first-stroke patients was smaller and not significant for a prior infarct in the left hemisphere only (n = 13; -4.8 points, 95% CI [-15.2, 5.6], *p* = .36), whereas patients with a prior infarct in the right hemisphere only (n = 14) gained 12.3 fewer points than first-stroke patients (95% CI [-22.1, -2.5], *p* = .014; Figure 4C). With visit as a categorical variable, the smaller gain at 12 months was significant with a prior right infarct (−11.7 points, *p* = .004) but not with a prior left infarct (−3.8 points, *p* = .41; Supplementary Table S1).

**Figure 4.**
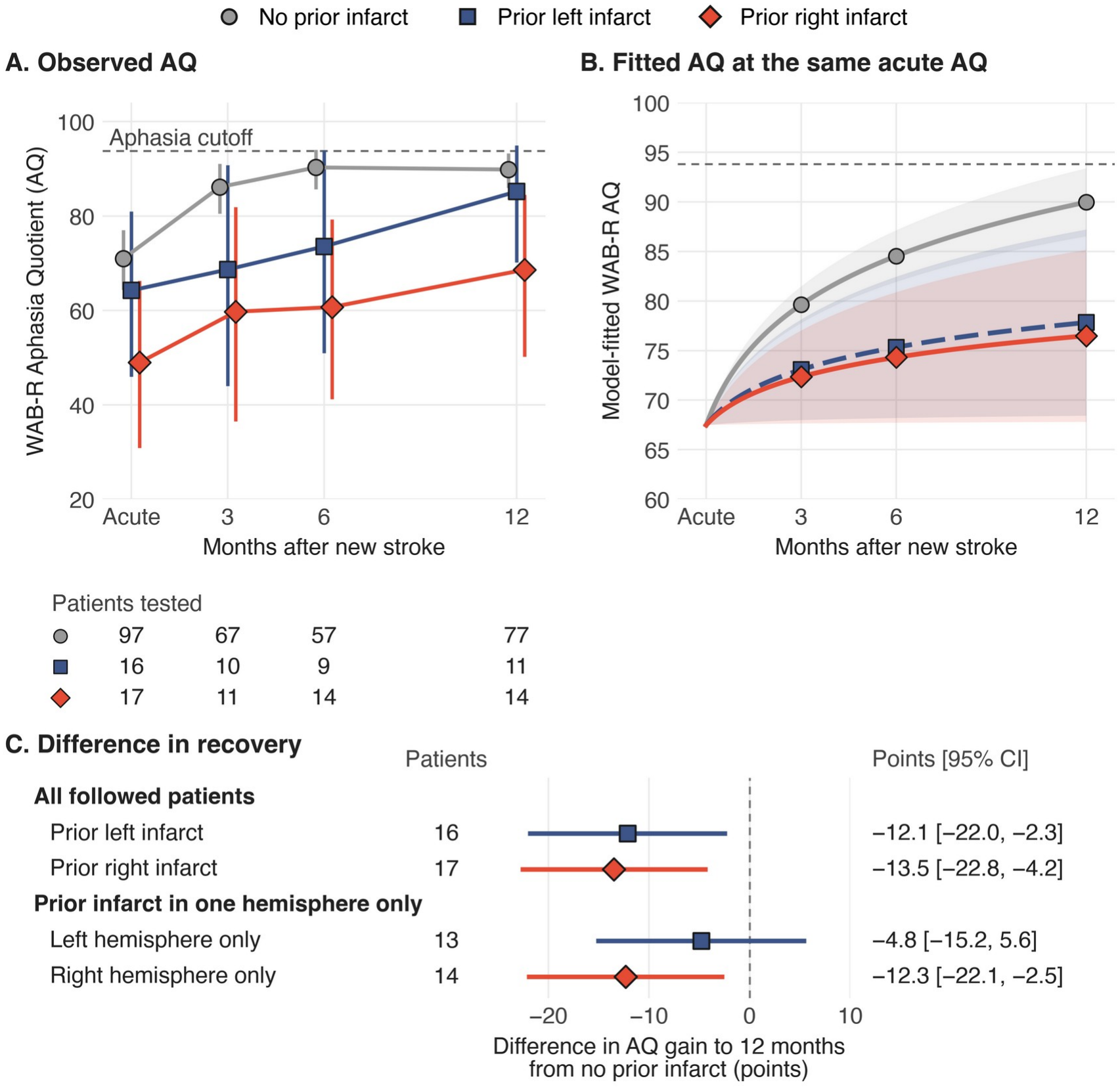
Language recovery over the first year. (A) Observed AQ at each visit in the 127 followed patients (means and 95% bootstrap CIs), with the number tested below the plot. (B) Model-fitted AQ trajectories with 95% CIs from the mean acute AQ of the followed cohort (67.5; prior left infarct dashed). The dashed horizontal line in A and B marks the aphasia cutoff (93.8). (C) Differences from patients without a prior infarct in AQ gain from the acute test to 12 months, at the same acute AQ (estimates and 95% CIs). The 3 followed patients with prior infarcts in both hemispheres are included in both prior-infarct groups in A and B and in the upper rows of C.

Among followed patients with acute aphasia, aphasia persisted at last follow-up in 10 of 13 patients with a prior left infarct (*p* = .13) and 12 of 14 with a prior right infarct (*p* = .034), compared with 33 of 63 without a prior infarct (Table 2). When only patients with acute aphasia were analyzed, the gain with a prior right infarct was also smaller (−18.3 points, 95% CI [-30.8, -5.9], *p* = .005), but the gain with a prior left infarct did not differ significantly from that of first-stroke patients (*p* = .14; Supplementary Table S1). The differences in AQ gain were similar after adjustment for sex, and group differences in object naming at last follow-up and in content units and semantic distance over the year were not significant (all *p* ≥ .058; Supplementary Table S1).

## 4 Discussion

After a new left-hemisphere stroke, a prior infarct was associated with attenuated first-year recovery. A prior right-hemisphere infarct was also associated with acute AQ below lesion-based prediction after larger new strokes, and with nominally more abnormal picture descriptions at matched aphasia severity, whereas in the main analyses of all strokes neither acute AQ nor observed minus predicted AQ differed significantly with a prior infarct in either hemisphere. Because the infarcted tissue was lost before the new stroke, these associations may be informative about whether tissue in each hemisphere supports language after a new left-hemisphere injury.

Less recovery in both prior-infarct groups accords with brain frailty accounts (Fladt et al., 2025; Goulart et al., 2026; Umarova et al., 2025), and in acute aphasia a brain frailty score, driven mainly by white matter changes, was associated with poorer language outcome at 90 days (Wischmann et al., 2026). Because part of the brain on which neuroplastic recovery depends is lost to a prior infarct before recovery begins (Wilson et al., 2027), recovery may be reduced even when the prior infarct adds little to the acute deficit. Other results fit these accounts less well, however. Admission NIHSS and acute AQ did not differ significantly with a prior infarct, unlike the higher admission NIHSS with chronic infarcts in thrombectomy patients (Fladt et al., 2025), and recovery was not significantly reduced with prior infarcts confined to the left hemisphere. Brain frailty measures are composites of atrophy, chronic infarcts, and small vessel disease across both hemispheres and do not distinguish where precisely the earlier damage is localized (Fladt et al., 2025; Goulart et al., 2026; Umarova et al., 2025). Moreover, after thrombectomy, chronic infarcts on the side of the new stroke predicted poor functional outcome, whereas contralateral infarcts did not (Bageac et al., 2023). The hemisphere of earlier damage may matter for language recovery, but we could not speak to this fully, as recovery did not differ significantly between the two prior-infarct groups, which were relatively small in sample size.

Recall that interhemispheric competition accounts suggest that right-hemisphere activity impedes recovery (reviewed in Billot & Kiran, 2024), so earlier loss of right-hemisphere tissue should spare or even benefit language, the opposite of what we observed. Inhibiting a specific right-hemisphere region can improve language (Turkeltaub et al., 2012), but a prior infarct removes tissue whatever its role, so its effect need not match that of targeted inhibition.

Accounts that assign the right hemisphere a supportive role differ in when it contributes. Right-hemisphere regions may be recruited as recovery proceeds, consistent with greater right-hemisphere activation at longer times since stroke, or they may be weakly active within a bihemispheric network and upregulated after left-hemisphere damage (Turkeltaub et al., 2026). Separately, in neurocomputational simulations, the intact side takes over function after unilateral damage (Schapiro et al., 2013). If the right hemisphere contributes from onset, a prior right infarct should lower acute performance below prediction, whereas if right-hemisphere regions are recruited only later, a prior right infarct should leave acute performance unaffected and reduce only recovery. In our analysis, with a prior right infarct, mean performance was below prediction within days of onset, but in the main analysis of all strokes the difference from first-stroke patients was not significant.

As such, in the regional hierarchy frameworks, spared left-hemisphere language regions best support recovery, and right-hemisphere homotopic regions, engaged early through homeostatic plasticity, become the main remaining resource as left-hemisphere damage grows (Billot & Kiran, 2024; Heiss & Thiel, 2006; Kiran et al., 2019). A prior right infarct may thus matter little after a small new stroke but more after a large one, whereas a prior left infarct would further damage the regions that best support recovery while leaving right homotopic regions intact. The lower-than-predicted acute AQ of patients with a prior right infarct after larger new strokes fits this account but requires further scrutiny, having come in this case from a data-driven median split of new lesion volume. The interaction with stroke size was not significant with continuous volume, nor was the difference significant with prediction from volume alone. In addition, right-hemisphere language activation was unrelated to lesion size in chronic stroke (Turkeltaub et al., 2026). Activation, however, does not establish necessity, and the size dependence observed here concerned acute performance rather than the chronic stage.

The discourse results, as discussed earlier, may reflect a second, direct mechanism. A loss of right-hemisphere compensation should grow with the size of the new left lesion, whereas a direct effect of right-hemisphere damage on discourse should appear at any lesion size and at matched aphasia severity. The greater semantic distance with a prior right infarct was closer to the second pattern, because it was present at matched aphasia severity and did not vary significantly with new stroke size. The predictability and coherence composite was also lower, in keeping with reports that after right-hemisphere stroke alone, discourse coherence is commonly impaired whereas Western Aphasia Battery global composites (i.e., Aphasia Quotient) rarely are (Blake et al., 2026). Neither difference remained significant after correction for multiple comparisons, and the difference in semantic distance was significant only when sample length was taken into account. With a prior left infarct, descriptions contained fewer content units at matched aphasia severity, although this difference was also not present when sample length was taken into account.

No measure of prior infarct location or disconnection was associated with worse acute language after correction, which may reflect the small size and scattered distribution of these infarcts. The nominal left-hemisphere associations with lower AQ were in superior temporal cortex, as hypothesized for damage added to the left language network (Goldberg et al., 2021). Damage there has been associated with more severe aphasia (Fridriksson, den Ouden, et al., 2018), impaired repetition (Kümmerer et al., 2013), and impaired speech recognition (Mirman et al., 2015). The one nominal right-hemisphere association was in the ventral anterior insula. After left-hemisphere stroke, the right anterior insula is more likely than in healthy adults to be activated during language tasks, which has been attributed to greater use of executive control regions (Stefaniak et al., 2021). In both hemispheres, however, language processing and overt speech mainly activate the dorsal anterior insula, whereas the ventral part – where this association was – is engaged mostly by social and emotional tasks (Kurth et al., 2010). Hence, these regional associations are likely best regarded as directional hypotheses for future studies.

The lesion-based model trained in first-stroke patients overestimated mean acute AQ with a prior right infarct, and results from examining recovery suggest that gains projected from first-stroke trajectories may be overestimated after a prior infarct. Adding prior left and prior right infarcts as predictors removed the mean overestimate in both groups, but predictions for individual patients did not improve and were less accurate with a prior left infarct. Chronic infarcts are common on admission FLAIR (Vynckier et al., 2022), and recording their hemisphere, volume, and location would allow such models to be recalibrated in larger samples. When a prior infarct is present, clinicians may consider counseling more cautiously about recovery and, when it is in the right hemisphere, assessing discourse beyond the Aphasia Quotient as well.

This study has several limitations. It was conducted at a single center, and the prior-infarct groups were small, so that only large differences could be detected. Patients with a prior right infarct were older, and unmeasured premorbid cognitive decline may have contributed despite adjustment for age and education, as may residual language impairment from a prior left infarct. Follow-up was incomplete, and, naturally, attrition bias cannot be excluded. The differences in recovery were based on few followed patients with a prior infarct and were significant in some sensitivity analyses but not in others. In particular, the smaller gain with a prior left infarct came largely from the few patients with prior infarcts in both hemispheres. Lastly, high-fidelity speech-language therapy information (e.g., dosage, frequency, intensity) between visits was not available, and intensive therapy may influence recovery (Wilson et al., 2027).

Much of what is known about recovery from aphasia comes from patients with a first stroke, yet many people who have a new stroke already have a prior infarct, and their recovery may follow a different course. We suggest that recovery cohorts and treatment trials enroll these patients and document prior infarcts with shared definitions so that data can be pooled across centers. Functional imaging repeated from the acute stage onward and combined with lesion data would then allow us to test whether right homotopic regions take over language function after a new left-hemisphere stroke, and which regions support recovery when right homotopic regions have already been damaged. The results may also guide, for example, noninvasive brain stimulation, because the hemisphere to stimulate may depend on where tissue was lost earlier, and some trials in aphasia have excluded patients with any prior stroke (e.g., Fridriksson, Rorden, et al., 2018; Zumbansen et al., 2022). Whether patients with a prior infarct benefit from earlier or more intensive speech-language therapy also remains to be tested. In clinical practice, patients with the same acute aphasia severity may recover less when they have a prior infarct, and a prior infarct on the admission scan is therefore a reason to reassess language throughout the first year.

## CRediT authorship contribution statement

**Manuel Jose Marte:** Conceptualization, Data curation, Formal analysis, Investigation, Methodology, Software, Visualization, Writing - original draft, Writing - review & editing. **Julie C. Gudenkauf:** Investigation, Writing - review & editing. **Lindsey Kelly:** Writing - review & editing. **Isidora Diaz-Carr:** Data curation, Writing - review & editing. **Andreia V. Faria:** Data curation, Funding acquisition, Methodology, Resources, Software, Writing - review & editing. **Melissa D. Stockbridge:** Funding acquisition, Methodology, Project administration, Writing - review & editing. **Argye E. Hillis:** Conceptualization, Funding acquisition, Investigation, Methodology, Project administration, Resources, Supervision, Writing - review & editing.

## Supplementary material

Supplementary material associated with this article comprises the Supplementary Methods, Supplementary Tables S1 to S4, and Supplementary Figure S1.

## Declaration of generative AI and AI-assisted technologies in the manuscript preparation process

During the preparation of this work the authors used Claude (Anthropic) to assist with drafting and editing the text and with writing code for the analyses and figures. After using this tool, the authors reviewed and edited the content as needed and take full responsibility for the content of the published article.

## Supporting information

STROBE checklist

## Acknowledgements

The authors sincerely thank the study participants and their families for their generous contribution of time and data, as well as research coordinators, speech-language pathologists who contributed to acute assessments, and our imaging technologists.

