## Supplementary material for "Prior infarcts in the left or right hemisphere and recovery from aphasia after a new left-hemisphere stroke"


### Supplementary Methods

*Prior infarct definition and masks.* Following consensus imaging standards (Duering et al., 2023; Wardlaw et al., 2013), a prior infarct was defined on admission fluid-attenuated inversion recovery (FLAIR) imaging either as a FLAIR-hypointense cavity with elevated apparent diffusion coefficient, with or without a hyperintense rim, or as chronic FLAIR-hyperintense tissue without cavitation. For each patient, chronic outlines were merged into one binary mask and normalized to Montreal Neurological Institute (MNI) space with the affine transform derived for the acute images. Voxels outside brain parenchyma or within 3 mm of the lateral ventricles were then removed to limit partial-volume contamination from cerebrospinal fluid, and prior infarct volumes and regional and tract measures were computed on the masked outlines. Hemispheres were classified from the outlined volume before this step. One prior right infarct retained less than 0.5 mL after it, so its volume was omitted from Table 1 and set to the group mean in the models of acute Aphasia Quotient (AQ) and recovery. All reported volumes refer to the size of the patient’s own brain.

*Disconnection and tract overlap.* For each new lesion and prior infarct, regional disconnection was computed from the streamlines of the HCP-842 tractography atlas (Yeh et al., 2018) used by the Lesion Quantification Toolkit (Griffis et al., 2019, 2021), as the percentage of the streamlines ending in each region that passed through the lesion. Tract overlap was the percentage of voxels lesioned in each of the 42 tracts of the XTRACT atlas (Warrington et al., 2020), with a tract defined as all voxels of nonzero probability.

*Choice of atlases.* Each atlas was used for a different measure of lesion damage. In the Brainnetome atlas (Fan et al., 2016), regions are defined by their structural connectivity and each has a counterpart in the other hemisphere, so the left language network could be matched with its right homologue. The atlas has also been used to compare left-hemisphere networks with their right homologues in chronic left-hemisphere stroke (Vladyko et al., 2026). Because a region can be disconnected without being lesioned itself, disconnection was estimated from the HCP-842 streamlines (Yeh et al., 2018) ending in each of the same regions. Named tracts were taken from the XTRACT atlas (Warrington et al., 2020), in which the same 19 tracts are defined in each hemisphere. Tract overlap is the extent of damage within a tract and not the proportion of its streamlines interrupted (Griffis et al., 2021).

*Discourse features and composites.* Linguistic annotation used Stanza (Qi et al., 2020). Predictability was measured as word surprisal under the GPT-2 language model (Radford et al., 2019) and as sentence-to-sentence coherence under BERT next-sentence prediction (Devlin et al., 2019). Description vectors came from the all-mpnet-base-v2 sentence-embedding model (Reimers & Gurevych, 2019). Each feature was standardized against healthy adults describing the same picture (50 for the updated Cookie Theft and 33 for the Precarious Painter). Features whose values correlated with sample length in healthy adults (marked in Table S2) were first residualized on log word count in the healthy group, and patients’ values were standardized against the healthy residuals. Sample sizes range from 76 to 100 because lexical diversity requires at least 50 words and first-50-word surprisal at least 25, noun-to-verb and determiner ratios require at least one word of each class, and utterance-level grammatical, surprisal, and coherence features require punctuated transcripts with at least two utterances. Composites were computed when at least half of their features were available (Table S2).

*Checks of the stroke-size analysis.* The comparison of observed minus predicted AQ among larger new strokes (10.4 mL or more) was checked with log new lesion volume added as a covariate, with a Freedman-Lane permutation test (20,000 permutations), with predictions from a model of log new lesion volume alone, and with observed AQ as the outcome, adjusted for log new lesion volume, age, and education. The interactions of a prior left and a prior right infarct with stroke size were also tested with log new lesion volume as a continuous variable (Table S3).

*Prediction with prior left and prior right infarcts added.* All 263 patients were divided into 10 folds stratified by prior-infarct group, repeated 10 times. In each training fold, the ridge model of the main analysis was fitted in first-stroke patients, whose own predictions came from an inner 10-fold cross-validation. A linear regression of AQ on this prediction, with or without indicators for a prior left and a prior right infarct, was then fitted to all training patients and applied to the held-out fold. Absolute errors were averaged over the 10 repetitions for each patient, and the two predictions were compared on the mean paired difference with a bootstrap 95% CI (20,000 resamples of patients) and a sign-flip permutation test of the mean (20,000 permutations; Table S3).

*Location of the prior infarct.* A region or tract was tested when the prior infarct lesioned or disconnected at least 1% of it in at least five patients. Each test related one outcome to the percentage of one Brainnetome region lesioned or disconnected by the prior infarct on that side, or to its overlap with one XTRACT tract, with adjustment for log prior infarct volume on that side, log new lesion volume, age, and education, and for picture stimulus in models of content units and semantic distance from healthy descriptions. One-sided Freedman-Lane permutation $p$ values counted permuted statistics at least as extreme in the direction of harm (lower AQ and content units, greater semantic distance). Benjamini-Hochberg correction was applied within each family of outcome, measure, and hemisphere for regions, and of outcome and measure for tracts (Table S4). The inferior longitudinal and uncinate fasciculi were not involved by 1% or more in at least five patients on either side and were not tested.

*Time scale.* Time since stroke entered the mixed-effects models as $\log(1 + \text{months})$. On the 390 AQ observations, a random-intercept model on this scale fitted better than one on linear time (Akaike information criterion 3305.1 versus 3381.0), and correlated random slopes improved the fit further (3283.8; likelihood-ratio $\chi^2(2) = 25.25$, $p < .001$). Final models were fitted by restricted maximum likelihood with Satterthwaite degrees of freedom. Group differences in slope were converted to differences in gain from the acute test to 12 months by multiplying by $\log(13) = 2.565$, the value of the time variable at 12 months. The model with visit as a categorical variable had random intercepts only.

*Additional measures.* Object naming was measured with the 30-item Boston Naming Test (Kaplan et al., 1983; Mack et al., 1992) and action naming with the Hopkins Action Naming Assessment (Breining et al., 2022), both as percentage correct. Nonverbal semantics was assessed with the Pyramids and Palm Trees test, spelling to dictation with subtest 40 of the Psycholinguistic Assessments of Language Processing in Aphasia (PALPA-40), both as percentage correct, and depressive symptoms with the Patient Health Questionnaire-9 (PHQ-9; 0 to 27).

*Missing data.* Education was missing for 6 first-stroke patients and was imputed with chained equations and predictive mean matching from demographic and clinical characteristics, lesion volume, and acute AQ in the wider stroke cohort at our center (median of 20 imputations). Table 1 and all models adjusted for education include the imputed values. Group differences in acute AQ, observed minus predicted AQ, and AQ gain to 12 months were similar without these 6 patients. For Table 1, admission National Institutes of Health Stroke Scale (NIHSS) scores (missing for 29 patients) and days from onset to testing (missing for 12) were imputed with the same method, each from the other and from prior-infarct group, age, sex, education, new lesion volume, and acute AQ. Handedness (missing for 4) was imputed from the same characteristics. Medians, quartiles, and the number of right-handed patients were averaged over 20 imputations, and the median $p$ value is reported. Group comparisons of admission NIHSS and days to testing were similar when only recorded values were used, and none of the three variables was used in any model.

*Detectable differences.* The smallest difference detectable with 80% power at two-sided $\alpha = .05$ was $(t_{.975,\text{df}} + z_{.80}) \times \text{SE}$, with the standard error (SE) and degrees of freedom of each model. For a prior left and a prior right infarct, it was 13.6 and 13.8 points in acute AQ, 12.8 and 13.0 points in observed minus predicted AQ, and 14.1 and 13.2 points in AQ gain to 12 months.

*Table S1.* Additional analyses of acute language, lesion-based prediction, and first-year recovery.

| Analysis | Total n (prior left, prior right) | Prior left infarct, estimate [95% CI] | *p* | Prior right infarct, estimate [95% CI] | *p* |
|---|---|---|---|---|---|
| *Acute WAB-R AQ, points* | | | | | |
| Prior infarct in one hemisphere only[a] | 263 (24, 23) | -6.0 [-16.7, 4.7] | .27 | -8.5 [-19.4, 2.4] | .13 |
| Patients who completed the PHQ-9 | 146 (22, 21) | -2.5 [-12.2, 7.2] | .61 | -12.9 [-22.7, -3.1] | .010 |
| The same patients, adjusted for PHQ-9 score | 146 (22, 21) | -2.4 [-12.0, 7.2] | .62 | -16.0 [-26.2, -5.8] | .002 |
| *Other acute measures* | | | | | |
| Aphasia or mild impairment (AQ < 96.7), odds ratio | 263 (33, 32) | 3.64 [1.02, 12.95] | .046 | 1.60 [0.35, 7.28] | .54 |
| Object naming (Boston Naming Test, 30 items), % | 190 (29, 29) | -3.0 [-13.9, 7.8] | .59 | -6.8 [-17.7, 4.0] | .22 |
| Action naming (Hopkins Action Naming Assessment), % | 178 (25, 27) | -2.7 [-14.0, 8.7] | .64 | -4.3 [-15.3, 6.8] | .45 |
| Nonverbal semantics (Pyramids and Palm Trees), % | 136 (19, 20) | -6.6 [-17.4, 4.2] | .23 | -4.6 [-15.3, 6.1] | .40 |
| Spelling to dictation (PALPA-40), % | 146 (20, 24) | 1.3 [-16.3, 18.9] | .88 | -12.1 [-28.4, 4.2] | .14 |
| Depressive symptoms (PHQ-9), adjusted for AQ, points | 146 (22, 21) | -0.1 [-2.4, 2.3] | .94 | 5.2 [2.8, 7.6] | < .001 |
| *Observed minus predicted AQ, points* | | | | | |
| Prior infarct in one hemisphere only[a] | 263 (24, 23) | -7.4 [-17.5, 2.8] | .15 | -11.9 [-22.2, -1.6] | .024 |
| *AQ gain from acute test to 12 months, points* | | | | | |
| Prior infarct in one hemisphere only[a] | 127 (13, 14) | -4.8 [-15.2, 5.6] | .36 | -12.3 [-22.1, -2.5] | .014 |
| Adjusted for sex | 127 (16, 17) | -12.2 [-22.1, -2.2] | .017 | -13.5 [-22.8, -4.1] | .005 |
| Patients with acute aphasia only | 87 (13, 14) | -9.7 [-22.7, 3.2] | .14 | -18.3 [-30.8, -5.9] | .005 |
| Visit as a categorical variable | 127 (16, 17) | -3.8 [-13.0, 5.3] | .41 | -11.7 [-19.8, -3.7] | .004 |
| *Other longitudinal outcomes* | | | | | |
| Object naming at last follow-up, adjusted for acute naming, % | 66 (8, 12) | -5.4 [-22.9, 12.0] | .54 | -15.1 [-30.8, 0.5] | .058 |
| Content units, change to 12 months, SD | 69 (4, 9) | 1.06 [-0.14, 2.25] | .082 | -0.44 [-1.35, 0.48] | .35 |
| Semantic distance from healthy descriptions, change to 12 months, SD | 69 (4, 9) | -0.76 [-3.15, 1.63] | .53 | -1.29 [-3.10, 0.52] | .16 |

Note: Estimates compare each prior-infarct group with patients without a prior infarct, with the adjustments of the corresponding main analysis unless stated. WAB-R AQ, Western Aphasia Battery-Revised Aphasia Quotient. Prior infarct volume was not a covariate in the rows for a prior infarct in one hemisphere only, patients with acute aphasia only, patients who completed the PHQ-9, or the other longitudinal outcomes. Object naming at last follow-up was also adjusted for months since stroke. Changes in content units and semantic distance were estimated in patients with at least two descriptions, without adjustment for acute AQ. [a]Patients with prior infarcts in both hemispheres formed a separate group (acute AQ -6.3, 95% CI [-23.4, 10.9], $p = .47$; observed minus predicted AQ 0.4, 95% CI [-15.8, 16.5], $p = .96$; AQ gain -36.6, 95% CI [-56.7, -16.5], $p < .001$, 3 followed).

*Table S2.* Acute picture description: all 37 automated features and five domain composites, with definitions.

| Feature: definition | Patients, n | Prior left infarct, difference [95% CI] | *p* (*q*) | Prior right infarct, difference [95% CI] | *p* (*q*) |
|---|---|---|---|---|---|
| *Individual features* | | | | | |
| Words produced (log): natural log of the number of words | 100 | -0.85 [-1.76, 0.06] | .067 (.38) | 0.91 [0.04, 1.78] | .040 (.33) |
| Filled pauses per 100 words: um, uh and similar fillers | 100 | 0.43 [-3.73, 4.59] | .84 (.94) | 3.05 [-0.90, 7.00] | .13 (.56) |

| Feature: definition | Patients, n | Prior left infarct, difference [95% CI] | $p$ ($q$) | Prior right infarct, difference [95% CI] | $p$ ($q$) |
| --- | --- | --- | --- | --- | --- |
| Word repetitions per 100 words: immediate repetitions of a word | 100 | -3.23 [-13.22, 6.77] | .52 (.82) | 2.33 [-7.17, 11.82] | .63 (.83) |
| Word cut-offs per 100 words[a]: words broken off before completion | 99 | 0.28 [-1.80, 2.35] | .79 (.90) | -0.89 [-2.85, 1.07] | .37 (.82) |
| Lexical diversity (MATTR-50): share of different words, averaged over moving 50-word windows | 76 | 0.34 [-0.89, 1.57] | .58 (.83) | 0.54 [-0.47, 1.56] | .29 (.79) |
| Honoré’s statistic: lexical richness that weights words used only once | 100 | 1.40 [-0.01, 2.82] | .052 (.38) | 0.05 [-1.29, 1.40] | .94 (.95) |
| Content-word frequency, Zipf scale: mean frequency of nouns, verbs, adjectives and adverbs in film subtitles, log scale | 100 | 0.52 [-1.03, 2.07] | .51 (.82) | -0.26 [-1.73, 1.21] | .72 (.85) |
| Noun age of acquisition: mean rated age at which the nouns used are learned | 94 | 0.48 [-0.91, 1.88] | .49 (.82) | 1.67 [0.30, 3.03] | .017 (.25) |
| Content-word frequency, per million: mean frequency of content words per million words | 100 | 0.84 [-0.52, 2.20] | .22 (.75) | -0.29 [-1.58, 1.00] | .66 (.84) |
| Pronouns relative to nouns: pronouns divided by pronouns plus nouns | 100 | 0.53 [-0.64, 1.69] | .37 (.82) | 0.02 [-1.08, 1.12] | .97 (.97) |
| Noun-to-verb ratio: nouns divided by verbs | 95 | -0.62 [-2.10, 0.85] | .40 (.82) | 0.45 [-1.00, 1.90] | .54 (.82) |
| Noun share: nouns per word | 100 | -1.17 [-2.57, 0.23] | .10 (.53) | -0.52 [-1.85, 0.81] | .44 (.82) |
| Verb share[a]: verbs per word | 100 | -0.30 [-1.73, 1.13] | .68 (.84) | 0.27 [-1.09, 1.63] | .69 (.84) |
| Adjective share[a]: adjectives per word | 100 | 0.60 [-1.12, 2.33] | .49 (.82) | -0.22 [-1.86, 1.42] | .79 (.90) |
| Adverb share: adverbs per word | 100 | -0.25 [-1.48, 0.97] | .68 (.84) | 0.90 [-0.26, 2.07] | .13 (.56) |
| Determiners per noun: articles and other determiners per noun | 99 | 1.33 [0.20, 2.46] | .021 (.26) | -0.27 [-1.34, 0.81] | .62 (.83) |
| Closed-class words: share of words tagged as determiners, pronouns, prepositions, conjunctions or auxiliaries | 100 | 0.29 [-0.82, 1.41] | .60 (.83) | -0.37 [-1.43, 0.69] | .49 (.82) |
| Function words: share of words on a function-word list | 100 | 1.23 [-0.53, 2.99] | .17 (.69) | -0.10 [-1.77, 1.57] | .90 (.95) |
| Idea density[a]: verbs, adjectives, adverbs, prepositions and conjunctions per word, an approximation of propositions per word | 100 | -0.12 [-1.46, 1.22] | .86 (.94) | -1.44 [-2.72, -0.17] | .027 (.29) |
| Short utterances (3 words or fewer): share of utterances of three words or fewer | 100 | 0.54 [-0.82, 1.91] | .43 (.82) | 0.70 [-0.60, 2.00] | .29 (.79) |
| Fragments: share of utterances lacking a main verb with a subject | 88 | 0.44 [-0.45, 1.33] | .33 (.79) | 0.34 [-0.54, 1.21] | .45 (.82) |
| Dependency distance: mean distance, in words, between each word and the word it depends on grammatically | 88 | 0.47 [-0.45, 1.38] | .31 (.79) | 0.86 [-0.04, 1.76] | .062 (.38) |
| Subordinating conjunctions per sentence: because, when, that and similar per utterance | 88 | -0.20 [-0.59, 0.20] | .33 (.79) | -0.12 [-0.51, 0.27] | .55 (.82) |
| Coordinating conjunctions per sentence: and, but, or per utterance | 88 | -0.02 [-0.41, 0.38] | .93 (.95) | -0.23 [-0.61, 0.16] | .25 (.75) |
| Verbs per sentence: verbs per utterance | 88 | 0.41 [-0.42, 1.24] | .33 (.79) | 0.31 [-0.51, 1.13] | .45 (.82) |
| Inflected verbs: share of verbs that carry tense or an auxiliary | 95 | 0.91 [0.07, 1.76] | .035 (.32) | -0.27 [-1.11, 0.56] | .51 (.82) |
| Content units[a]: share of the picture’s content units that at least one-third of healthy adults name | 100 | 0.08 [-0.95, 1.11] | .88 (.94) | -0.95 [-1.92, 0.03] | .058 (.38) |
| Content units per 100 words[a]: content units named per 100 words | 100 | -0.80 [-2.05, 0.44] | .20 (.71) | 0.35 [-0.83, 1.53] | .55 (.82) |
| Utterances with no content units: share of utterances that name no content unit | 88 | 1.06 [0.25, 1.87] | .011 (.25) | 0.16 [-0.64, 0.96] | .69 (.84) |
| Semantic distance from healthy descriptions[a]: cosine distance of the description’s sentence embedding from the mean embedding of healthy adults’ descriptions | 100 | -0.28 [-1.33, 0.77] | .60 (.83) | 1.49 [0.49, 2.49] | .004 (.24) |

| Feature: definition | Patients, n | Prior left infarct, difference [95% CI] | $p$ ($q$) | Prior right infarct, difference [95% CI] | $p$ ($q$) |
| --- | --- | --- | --- | --- | --- |
| Adjacent-utterance similarity[a]: mean similarity of the sentence embeddings of successive utterances | 87 | -0.20 [-0.94, 0.54] | .60 (.83) | 0.04 [-0.69, 0.78] | .91 (.95) |
| Word surprisal[a]: mean surprisal per word under the GPT-2 language model, in bits; higher is less predictable | 87 | 0.32 [-1.51, 2.15] | .73 (.85) | 0.71 [-1.10, 2.52] | .44 (.82) |
| Word surprisal, first 50 words[a]: the same, over the first 50 words | 82 | -0.74 [-1.85, 0.38] | .19 (.71) | 1.58 [0.46, 2.71] | .006 (.24) |
| Context gain, previous utterance: drop in surprisal per word when the previous utterance is given as context | 87 | -0.49 [-1.69, 0.72] | .42 (.82) | 0.36 [-0.83, 1.55] | .55 (.82) |
| Context gain, all earlier utterances: drop in surprisal per word when all earlier utterances are given as context | 87 | -2.20 [-4.98, 0.57] | .12 (.56) | 3.46 [0.72, 6.21] | .014 (.25) |
| Restatement of earlier content[a]: mean of each utterance’s highest similarity to any earlier utterance | 87 | -0.73 [-1.98, 0.51] | .25 (.75) | 0.80 [-0.44, 2.03] | .20 (.71) |
| Next-sentence coherence: mean log-odds that each utterance follows the previous one, under BERT next-sentence prediction | 87 | -0.41 [-1.12, 0.30] | .25 (.75) | 0.06 [-0.64, 0.76] | .86 (.94) |
| *Domain composites (higher is closer to healthy adults)* | | | | | |
| Macrostructure and informativeness: content units and content units per 100 words, minus utterances with no content units and semantic distance from healthy descriptions | 100 | -0.38 [-1.11, 0.35] | .31 (.81) | -0.52 [-1.21, 0.18] | .14 (.71) |
| Fluency and efficiency: words produced, minus filled pauses, repetitions and cut-offs | 100 | 0.38 [-2.33, 3.09] | .78 (.87) | -0.88 [-3.46, 1.69] | .50 (.81) |
| Lexical specificity: lexical diversity, Honoré’s statistic, noun age of acquisition and noun share, minus content-word frequency (Zipf) and pronouns relative to nouns | 100 | -0.01 [-0.91, 0.88] | .97 (.97) | 0.32 [-0.53, 1.17] | .46 (.81) |
| Syntactic complexity: dependency distance, subordinating conjunctions, verbs per sentence and inflected verbs, minus short utterances and fragments | 88 | 0.12 [-0.39, 0.63] | .64 (.81) | -0.13 [-0.64, 0.37] | .60 (.81) |
| Predictability and coherence: adjacent-utterance similarity and next-sentence coherence, minus both surprisal measures and restatement | 87 | 0.12 [-0.41, 0.66] | .64 (.81) | -0.58 [-1.11, -0.05] | .032 (.32) |
| *Sensitivity analyses, not adjusted for sample length* | | | | | |
| Content units (Table 3), with adjustment for acute AQ | 100 | -0.63 [-1.17, -0.09] | .024 | 0.12 [-0.40, 0.63] | .65 |
| Semantic distance from healthy descriptions | 100 | 0.29 [-0.57, 1.16] | .50 | 0.64 [-0.19, 1.46] | .13 |

Note: Differences in SD of healthy adults describing the same picture, from patients without a prior infarct, adjusted for acute AQ, log new lesion volume, age, education, and picture stimulus. For individual features, positive values indicate higher values than in first-stroke patients. For composites, higher values are closer to healthy adults. $q$, $p$ value with Benjamini-Hochberg correction across the 74 feature tests and separately across the 10 composite tests. [a]Residualized on log word count in healthy adults.

*Table S3.* Checks of the stroke-size analysis and prediction with prior left and prior right infarcts added.

| Analysis | Total n (prior left, prior right) | Prior left infarct, estimate [95% CI] | $p$ | Prior right infarct, estimate [95% CI] | $p$ |
| --- | --- | --- | --- | --- | --- |
| *Observed minus predicted AQ after larger new strokes (≥ 10.4 mL), points* | | | | | |
| Main analysis (Table 2) | 132 (14, 14) | -6.2 [-22.4, 10.1] | .45 | -18.5 [-34.7, -2.4] | .025 |
| Adjusted for log new lesion volume | 132 (14, 14) | -5.6 [-22.2, 10.9] | .50 | -19.0 [-35.3, -2.6] | .024 |
| Permutation test | 132 (14, 14) | -6.2 | .46 | -18.5 | .025 |
| AQ predicted from lesion volume alone | 132 (14, 14) | -8.3 [-26.1, 9.4] | .35 | -14.2 [-31.7, 3.3] | .11 |
| Observed AQ as the outcome | 132 (14, 14) | -8.7 [-26.3, 8.9] | .33 | -14.2 [-31.6, 3.1] | .11 |
| *Interaction with new stroke size, points* | | | | | |
| Larger versus smaller new stroke | 263 (33, 32) | -4.3 [-22.0, 13.5] | .64 | -21.0 [-38.9, -3.2] | .021 |
| Log new lesion volume, per log mL | 263 (33, 32) | -0.5 [-7.1, 6.2] | .89 | -4.1 [-10.1, 1.8] | .17 |
| *Prior infarcts added to the cross-validated prediction of acute AQ, points* | | | | | |
| Change in mean absolute error | 263 (33, 32) | 2.4 [0.6, 4.2] | .012 | 2.3 [-0.4, 5.0] | .11 |
| Mean observed minus predicted AQ, without and with prior infarcts | 263 (33, 32) | -4.3 and 0.1 | | -8.6 and 0.0 | |

Note: Except in the last section, estimates compare each prior-infarct group with first-stroke patients, and negative values indicate AQ further below prediction (or lower AQ, where observed AQ is the outcome). In first-stroke patients, observed minus predicted AQ averaged 2.4 points (95% CI [-1.0, 5.7]) after smaller and -2.5 points (95% CI [-8.0, 2.9]) after larger new strokes, with mean absolute errors of 12.1 and 21.9 points. In the last section, values describe the patients in each prior-infarct group, and a positive change indicates higher error with prior infarcts in the model.

*Table S4.* One-sided tests of prior infarct location and structural disconnection within the areas of interest.

| Outcome | Measure of the prior infarct | Tests, n | Patients with 1% or more involved, median (minimum) | One-sided $p < .05$, n | Smallest $q$ |
| --- | --- | --- | --- | --- | --- |
| WAB-R AQ | Percent lesioned, left regions | 20 | 7 (5) | 2 | .23 |
| WAB-R AQ | Percent disconnected, left regions | 28 | 13 (7) | 1 | .36 |
| WAB-R AQ | Percent lesioned, right regions | 20 | 10 (5) | 1 | .18 |
| WAB-R AQ | Percent disconnected, right regions | 27 | 16 (10) | 0 | .46 |
| WAB-R AQ | Percent overlap, tracts | 10 | 9.5 (5) | 0 | .41 |
| Content units | Percent lesioned, left regions | 4 | 5.5 (5) | 0 | .76 |
| Content units | Percent disconnected, left regions | 20 | 6 (5) | 0 | .81 |
| Content units | Percent lesioned, right regions | 14 | 7 (5) | 0 | .99 |
| Content units | Percent disconnected, right regions | 25 | 8 (5) | 0 | $> .99$ |
| Content units | Percent overlap, tracts | 7 | 6 (5) | 0 | .98 |
| Semantic distance from healthy descriptions | Percent lesioned, left regions | 4 | 5.5 (5) | 0 | .63 |
| Semantic distance from healthy descriptions | Percent disconnected, left regions | 20 | 6 (5) | 0 | .62 |
| Semantic distance from healthy descriptions | Percent lesioned, right regions | 14 | 7 (5) | 0 | .90 |
| Semantic distance from healthy descriptions | Percent disconnected, right regions | 25 | 8 (5) | 0 | .99 |
| Semantic distance from healthy descriptions | Percent overlap, tracts | 7 | 6 (5) | 0 | .71 |
| *Tests with one-sided* $p < .05$ | | | | | |
| WAB-R AQ | Right ventral anterior insula (lesioned); -1.62 per 1% | | 7 | $p = .009$ | .18 |
| WAB-R AQ | Left caudal superior temporal gyrus (area 22) (lesioned); -2.44 per 1% | | 9 | $p = .012$ | .23 |
| WAB-R AQ | Left primary auditory cortex (areas 41/42) (lesioned); -0.84 per 1% | | 13 | $p = .038$ | .38 |
| WAB-R AQ | Left anterior superior temporal sulcus (disconnected); -0.50 per 1% | | 17 | $p = .044$ | .36 |

Note: Tests are one-sided permutation tests (100,000 permutations) in 263 patients for AQ and 100 for content units and semantic distance from healthy descriptions. $q$, $p$ value with Benjamini-Hochberg correction within each outcome and measure, and for regions within each hemisphere. Regions are Brainnetome subregions, and tracts are XTRACT tracts.

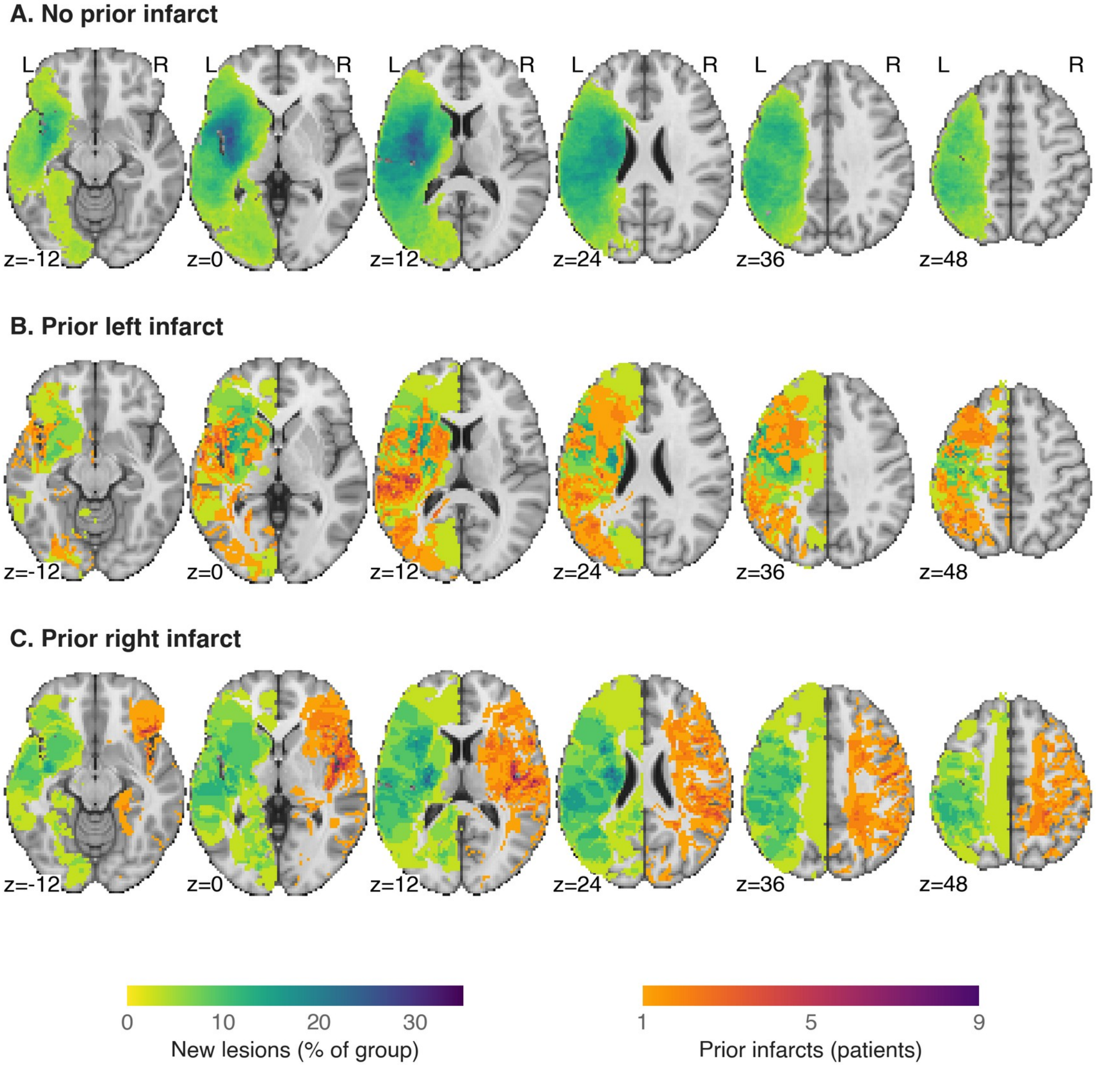


*Figure S1.* New left-hemisphere lesions and prior infarcts. (A) New lesions in patients without a prior infarct (n = 207). (B, C) New lesions with prior infarcts overlaid in patients with a prior left (n = 33) and a prior right infarct (n = 32). The 9 patients with prior infarcts in both hemispheres appear in both. New lesions are shown as the percentage of patients (yellow-green to dark blue; at least 3% in A) and prior infarcts as the number of patients (orange to dark purple). Axial MNI slices, left hemisphere on the left.
