## Supplementary material for "Prior infarcts in the left or right hemisphere and recovery from aphasia after a new left-hemisphere stroke": STROBE checklist

### STROBE checklist for cohort studies

Manuscript: Prior infarcts in the left or right hemisphere and recovery from aphasia after a new left-hemisphere stroke. Locations are sections of the manuscript or its supplement.

| Item | Recommendation (shortened) | Where reported |
| --- | --- | --- |
| 1a | Study design in the title or abstract | Abstract (“We studied 263 patients with acute left-hemisphere ischemic stroke”; “127 followed patients”). Design named in 2.2 Participants |
| 1b | Informative, balanced abstract | Abstract |
| 2 | Background and rationale | 1 Introduction, paragraphs 1 to 7 |
| 3 | Objectives and prespecified hypotheses | 1 Introduction, last paragraph; Figure 1C |
| 4 | Key elements of study design early in the paper | 2.2 Participants; Figure 1 |
| 5 | Setting, locations, dates | 2.2 Participants (Johns Hopkins Hospital, Johns Hopkins Bayview Medical Center). The enrollment dates are not stated |
| 6a | Eligibility, sources of participants, follow-up | 2.2 Participants; 2.3 Neuroimaging (minimum volume of a prior infarct); 2.4 Language assessments; 2.5 Statistical analysis, Recovery |
| 6b | Matching criteria | Not applicable (unmatched) |
| 7 | Outcomes, exposures, predictors, confounders | 2.3 Neuroimaging; 2.4 Language assessments; 2.5 Statistical analysis |
| 8 | Data sources and measurement | 2.3 Neuroimaging; 2.4 Language assessments; Supplementary Methods |
| 9 | Efforts to address bias | 2.3 Neuroimaging (blinding to language scores); 2.5 Statistical analysis |
| 10 | Study size | 2.5 Statistical analysis, Sample size and preregistration (detectable differences); Supplementary Methods, Detectable differences. The basis for the sample size is not stated |
| 11 | Quantitative variables | 2.5 Statistical analysis (log volumes, median split at 10.4 mL) |
| 12a | Statistical methods, control of confounding | 2.5 Statistical analysis |
| 12b | Subgroups and interactions | 2.5 Statistical analysis, Lesion-based prediction and Recovery |
| 12c | Missing data | 2.2 Participants (recorded age, sex, and lesion volume required); Table 1, note (values imputed for handedness, education, admission NIHSS, and days to testing); Supplementary Methods, Missing data, and Prior infarct definition and masks (one omitted volume) |
| 12d | Loss to follow-up | 2.5 Statistical analysis, Recovery (mixed-effects models of all available visits); 4 Discussion, limitations paragraph |
| 12e | Sensitivity analyses | 2.5 Statistical analysis; Supplementary Tables S1, S2, and S3 |
| 13a | Numbers at each stage | 2.2 Participants, Figure 1A, and Figure 4A (patients analyzed and tested at each visit). Numbers screened are not reported |

| Item | Recommendation (shortened) | Where reported |
| --- | --- | --- |
| 13b | Reasons for non-participation | Not reported |
| 13c | Flow diagram | Figure 1A |
| 14a | Characteristics of participants | 3.1 Patients and prior infarcts; Table 1 |
| 14b | Participants with missing data per variable | Table 1, note; Supplementary Table S1 (number of patients tested); Supplementary Methods, Missing data |
| 14c | Follow-up time | 2.5 Statistical analysis, Recovery; Figures 1C and 4A |
| 15 | Outcome events or summary measures over time | 3.5 Recovery over the first year; Figure 4 |
| 16a | Unadjusted and adjusted estimates, precision | 3.2 to 3.5; Tables 2 and 3 (adjusted estimates with 95% CIs); Table 1 and Figure 4A (unadjusted values) |
| 16b | Category boundaries | 2.4 Language assessments (AQ cutoffs); 2.5 Statistical analysis (10.4 mL) |
| 16c | Absolute risk | Table 2 (aphasia persisting at last follow-up, counts) |
| 17 | Other analyses | 3.2 to 3.5; Supplementary Tables S1 to S4 |
| 18 | Key results | 4 Discussion, paragraph 1 |
| 19 | Limitations | 4 Discussion, limitations paragraph |
| 20 | Cautious interpretation | 4 Discussion |
| 21 | Generalizability | 4 Discussion, limitations paragraph (single center) |
| 22 | Funding and role of funders | Funding |
